# Deciphering the genetic architecture of MASH through a pathology-informed multivariate genetic framework

**DOI:** 10.64898/2026.12.29.26371586

**Authors:** Mingyi Du, Shixuan Zhang, Fei Wu, Kang Shang, Hui Gao, Lishang Yang, Tianting Pu, Tiejun Zhang, Yanfeng Jiang, Jiucun Wang, Li Jin, Dayan Sun, Zhenqiu Liu, Xingdong Chen

## Abstract

Metabolic dysfunction-associated steatohepatitis (MASH) can progress to cirrhosis and hepatocellular carcinoma, yet its genetic discovery has been constrained by the scarcity of liver histology in population cohorts. Here we used genomic structural equation modeling to integrate five quantitative traits reflecting the key pathological features of MASH: hepatic steatosis, hepatocellular injury and fibroinflammation. A multivariate genome-wide association study (effective sample size of 240,374) identified 103 loci associated with the resulting MASH genetic factor. Genome-wide fine-mapping and gene prioritization identified 133 candidate effector genes. Cell-type-specific analyses implicated *PANX1* expression in hepatocytes and MAF and MAFB regulatory programs in Kupffer cells. Convergent evidence from common and rare variants and single-cell transcriptomics suggested *SLC33A1* and *SLC30A10* as potential therapeutic targets for MASH. Drug-gene set enrichment prioritized four lipid-lowering agents followed by talinolol, a selective β_1_-adrenoceptor antagonist. In mice with diet-induced MASH, talinolol attenuated hepatocellular injury, with histological evidence of reduced lipid accumulation and collagen deposition. Together, our study establishes a framework for integrating the genetics of complementary pathological features to guide therapeutic target discovery and drug repurposing in MASH.

## Introduction

Metabolic dysfunction-associated steatotic liver disease (MASLD) affects approximately 38% of adults worldwide^1–3^. Its progressive form, metabolic dysfunction-associated steatohepatitis (MASH), is characterized by hepatic steatosis, hepatocellular injury and ballooning, and lobular inflammation, often accompanied by varying degrees of fibrosis^4,5^. MASH can progress to cirrhosis and hepatocellular carcinoma (HCC), contributing increasingly to the global burden of liver-related morbidity and mortality^6,7^. The recent accelerated approvals of resmetirom and semaglutide by the US Food and Drug Administration have expanded treatment options for adults with non-cirrhotic MASH and moderate-to-advanced fibrosis^8^. However, fewer than half of treated participants in either phase 3 trial met the prespecified endpoint for fibrosis improvement, highlighting the need for additional therapeutic approaches^9,10^.

Human genetics offers a powerful approach to elucidating disease mechanisms and identifying therapeutic targets^11^. Genome-wide association studies (GWASs) of clinically defined MASLD^12–16^ and imaging-derived liver fat^17^ have identified numerous susceptibility loci, including *PNPLA3*, *TM6SF2*, and *GCKR*, providing insights into the genetic regulation of hepatic lipid metabolism. Human genetic discoveries have also informed the development of RNA-based therapies targeting *PNPLA3* and *HSD17B13*, both of which have entered clinical evaluation for MASH^18-21^.

However, genetic susceptibility to hepatic steatosis does not fully account for susceptibility to steatohepatitis. For example, a protein-truncating variant in *HSD17B13* is associated with a lower risk of steatohepatitis without a corresponding reduction in hepatic steatosis^22^. This distinction suggests that genetic studies of liver fat alone may overlook therapeutic targets relevant to hepatocellular injury and inflammation. Large-scale genetic studies of MASH have been constrained by the limited availability of liver histology in population cohorts^23^. Individual noninvasive biomarkers, although widely available, capture only selected aspects of MASH pathology. A genetic approach that integrates these complementary features could extend discovery beyond hepatic steatosis to the processes underlying hepatocellular injury and fibroinflammation, with implications for therapeutic target identification^24^.

Here we developed a pathology-informed genetic model of MASH by integrating GWAS summary statistics for five quantitative traits reflecting hepatic steatosis, hepatocellular injury and fibroinflammation. To resolve the genetic architecture, we integrated genome-wide fine-mapping with regulatory and single-cell analyses, molecular quantitative trait locus (QTL) data and rare coding variation to identify relevant cellular processes and prioritize candidate effector genes. To assess the translational potential of these genetic findings, we evaluated the utility of a MASH polygenic risk score (PRS) for stratifying fibrosis risk and incident liver disease. We further leveraged human genetic evidence to identify approved drugs with potential for repurposing and assessed the therapeutic effects in a mouse model of MASH.

## Results

### A hierarchical genetic model of MASH-related traits

The study design is shown in **Fig. 1**. We applied genomic structural equation modeling (Genomic SEM)^25^ to integrate GWAS summary statistics of five quantitative traits (MRI-derived proton density fat fraction (MRI-PDFF), alanine aminotransferase (ALT), aspartate aminotransferase (AST), platelet count (PLT), and MRI-derived iron-corrected T1 mapping (cT1)) to construct a pathology-informed MASH genetic architecture (**Fig. 1**; **Supplementary Table 1**; **Supplementary Figs. 1-2**). The five GWASs collectively included more than 1.2 million participants of European ancestry. SNP-based heritability estimates ranged from 10% to 40% across the five traits, and genetic correlations were strongest between ALT and AST (*r_g_* = 0.68) and between MRI-cT1 and MRI-PDFF (*r_g_* = 0.55; **Supplementary Tables 2-3**; **Supplementary Fig. 3**).

**Fig. 1.**
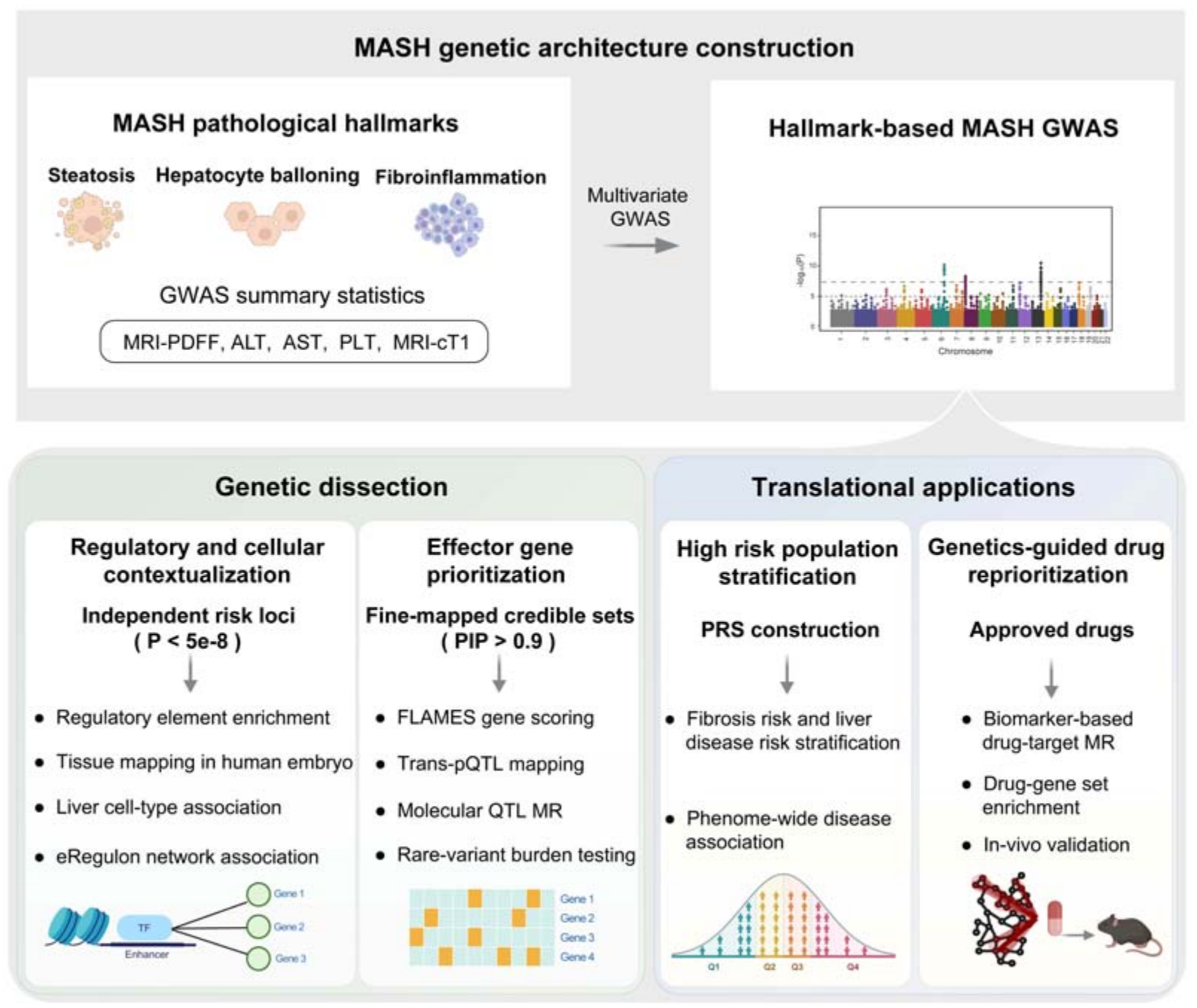
Overview of study design. We conducted a hallmark-based multivariate GWAS of MASH by integrating genetic data across five quantitative traits reflecting its key pathological features. We subsequently investigated the regulatory and cellular contexts of MASH genetic susceptibility, prioritized candidate effector genes and explored translational applications in polygenic risk stratification and genetics-guided drug repurposing. MRI, magnetic resonance imaging. PDFF, proton density fat fraction. cT1, iron-corrected T1. ALT, alanine aminotransferase. AST, aspartate aminotransferase. PLT, platelet count. TF, transcription factor. eRegulon, enhancer regulon. PIP, posterior inclusion probability. FLAMES, fine-mapped locus assessment model of effector genes. QTL, quantitative trait locus. pQTL, protein quantitative trait locus. MR, Mendelian randomization. PRS, polygenic risk score. Q1-Q4, PRS quartiles from lowest to highest.

To characterize their shared genetic architecture, we performed exploratory factor analysis (EFA) using genetic covariance estimates from odd-numbered chromosomes. The Kaiser-Meyer-Olkin statistic was 0.56, and parallel analysis supported a two-factor structure **(Supplementary Table 4**; **Supplementary Fig. 4)**. The two factors explained 49.7% of the variance, compared with 33.4% for a single-factor model. ALT and AST loaded predominantly on the first factor, with a smaller contribution from reverse-coded PLT, whereas MRI-PDFF and MRI-cT1 loaded predominantly on the second factor (**Fig. 2a**; **Supplementary Table 5**).

**Fig. 2.**
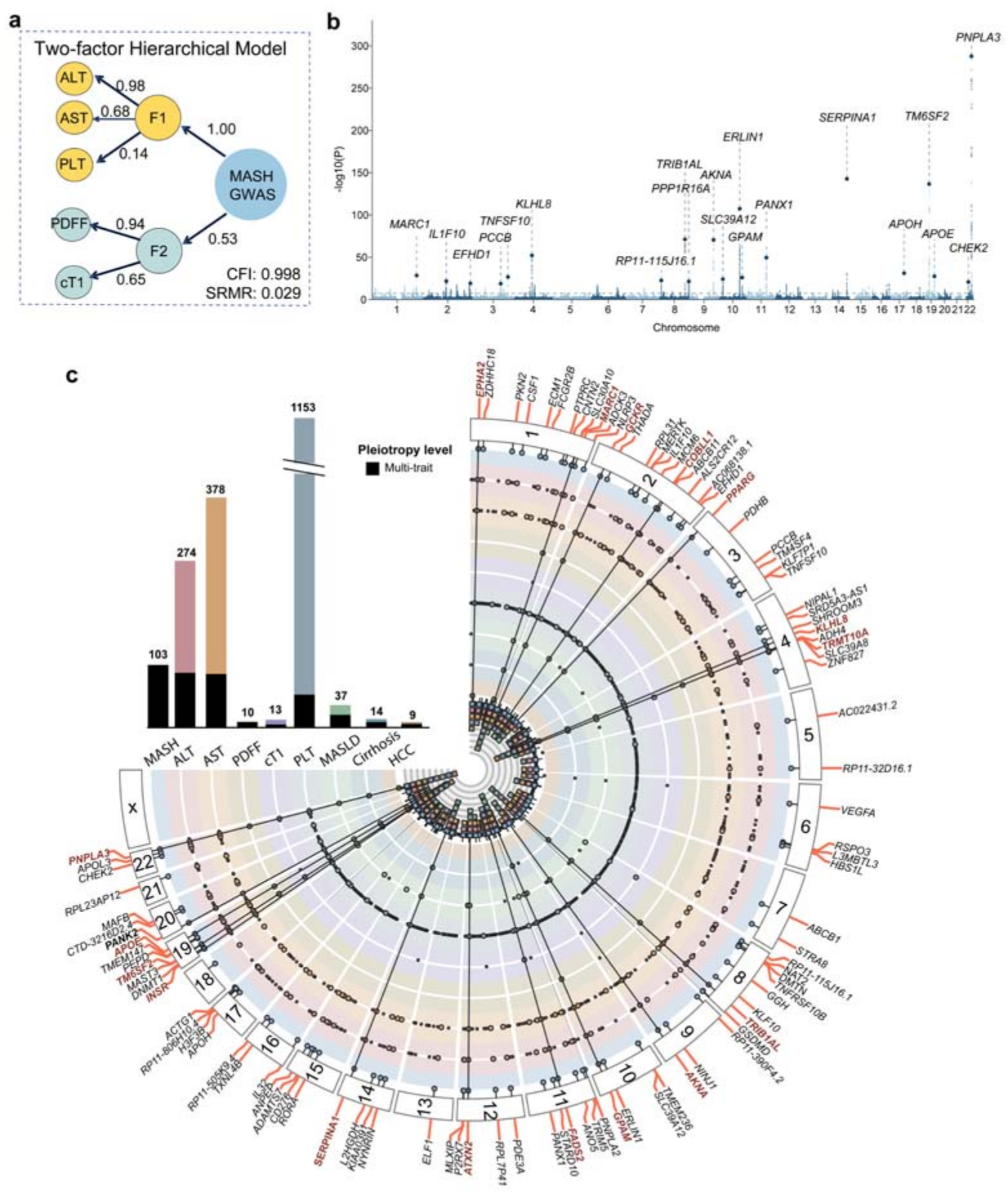
Multivariate GWAS of the MASH factor and genomic overlap with contributing traits and clinical liver diseases. **a,** Hierarchical genetic model fitted using genetic covariance estimates from even-numbered autosomes. ALT, AST and reverse-coded PLT load on the first-order factor F1, whereas PDFF and cT1 load on F2. Both first-order factors load on the higher-order MASH factor. Numbers on the arrows indicate standardized factor loadings. Model fit is summarized by the comparative fit index (CFI) and standardized root mean square residual (SRMR). **b,** Manhattan plot of MASH associations. The gray dashed line marks the genome-wide significance threshold (*P* < 5×10^-8^). Top 20 strongest association signals are labeled by nearest genes. **c,** Fuji plot showing regional overlap across the MASH, its five contributing traits and three clinical liver diseases, including MASLD, cirrhosis and HCC. Each colored concentric track represents one phenotype. A lead variant for another phenotype was assigned to a MASH locus if it lay within 250 kb of a MASH lead variant. Red gene labels and black radial lines highlight MASH loci shared across five or more phenotypes. The bar plot shows the total number of genome-wide significant loci per phenotype, with black segments indicating loci shared across phenotypes and colored segments indicating phenotype-specific loci.

We subsequently evaluated this structure using genetic covariance estimates from even-numbered chromosomes. A hierarchical model in which the two first-order factors loaded onto a higher-order MASH genetic factor provided a better fit than a single common-factor model (CFI = 0.998 versus 0.950; SRMR = 0.029 versus 0.130; **Fig. 2a**; **Supplementary Tables 6-7**). The final hierarchical model was locally identified, with a full-rank Jacobian matrix (11 of 11). These results support a hierarchical genetic architecture in which distinct but related pathological dimensions contribute to a shared MASH genetic factor.

### Genetic loci associated with the MASH factor

Using genetic covariance estimates from all autosomes, we performed a multivariate GWAS of the latent MASH factor, hereafter referred to as MASH, testing 4,901,762 SNPs. The estimated effective sample size was 240,374, and SNP-based heritability was 10.9% (s.e. = 0.0118). FUMA clumping^26^ identified 167 lead SNPs across 107 genomic loci at *P* <5 × 10^-8^. Subsequent conditional and joint analysis^27^ retained 113 conditionally independent associations across 103 loci **(Fig. 2b**; **Supplementary Table 8)**. Of these loci, 40 had been previously associated with MASLD or MASH-related traits, whereas 63 (61.2%) had not been reported in these disease contexts. Among previously less reported loci, the strongest associations were near *PANX1* (rs7117339, *P* = 2.59 × 10^-50^), *TNFSF10* (rs142552223, *P* = 1.81 × 10^-27^) and *IL1F10* (rs13409360, *P* = 1.71 × 10^-22^). Additional signals mapped near *MERTK*, *NLRP3* and *MAFB* **(Supplementary Table 8)**.

Ten of the 113 conditionally independent variants were annotated as missense, including rs2642438 in *MTARC1* and rs58542926 in *TM6SF2*, both previously associated with liver fat or steatotic liver disease^12,28^. Missense variants at previously unreported loci included rs11545078 in *GGH* (*P* = 9.33 × 10^-10^) and rs3737240 in *ECM1* (*P* = 2.50 × 10^-8^) **(Supplementary Table 8**). Regulatory annotation using RegulomeDB^29^ identified 12 variants with regulatory probability scores above 0.8, including seven at previously unreported loci. These included the missense variant rs11545078 in *GGH* (0.860) and the intergenic variant rs13409360 near *IL1F10* (0.874). At the *PANX1* locus, the intronic variant rs138436783 showed relatively higher predicted regulatory scores in liver, blood and vascular tissues (**Supplementary Table 9**; **Supplementary Fig. 5**). Together, these findings expand the known genetic architecture of MASH and highlight both potentially protein-altering and regulatory variants at previously unreported loci.

### Genetic overlap with component traits and clinical liver diseases

To characterize the genetic relationships between MASH and related liver phenotypes, we performed GWAS meta-analyses of MASLD, cirrhosis and HCC across five cohorts, comprising 41,686, 22,296 and 4,660 cases, respectively **(Supplementary Table 10)**. MASH showed substantial genetic correlations with MASLD (*r_g_* = 0.724), cirrhosis (*r_g_* = 0.543), and HCC (*r_g_* = 0.654), with all *P* <1 × 10^-10^ **(Supplementary Table 11**; **Supplementary Fig. 6**). At the locus level, 90 of the 103 MASH-associated loci overlapped with at least two of the five contributing traits, and 17 showed broader overlap across at least five phenotypes **(Fig. 2c**; **Supplementary Table 12)**. In addition, 22 MASH loci overlapped at least one of the three clinical liver diseases. Five loci, encompassing *MTARC1*, *HSD17B13*, *TM6SF2*, *APOE* and *PNPLA3*, were associated with all three clinical outcomes, consistent with the established roles of these regions in steatotic liver disease and liver disease progression^12,30–33^. The *PNPLA3* locus showed the broadest pleiotropic pattern, with associations spanning all five contributing traits as well as MASLD, cirrhosis and HCC. Loci overlapping MASLD alone included *PPARG* and *AKNA*, whereas *GPAM* and *TRMT10A* overlapped both MASLD and cirrhosis. Only one locus (*EPHA2*) overlapped HCC alone. Collectively, these findings reveal substantial genetic correlations between MASH and clinical liver diseases, alongside heterogeneous patterns of locus-level overlap.

### Regulatory and cellular contexts of MASH genetic susceptibility

We first examined the enrichment of MASH-associated loci across functional genomic annotations. The strongest enrichment was observed in liver enhancer states (odds ratio (OR) = 8.48, false discovery rate (FDR) = 1.26 × 10^-11^), with additional enrichment in promoter-like and proximal enhancer-like elements. Transcription factor-binding annotations showed enrichment for HNF4G (OR = 4.87, FDR = 2.44 × 10^-10^) and MAF (OR = 3.32, FDR = 8.56 × 10^-7^) (**Fig. 3a**; **Supplementary Table 13**).

**Fig. 3.**
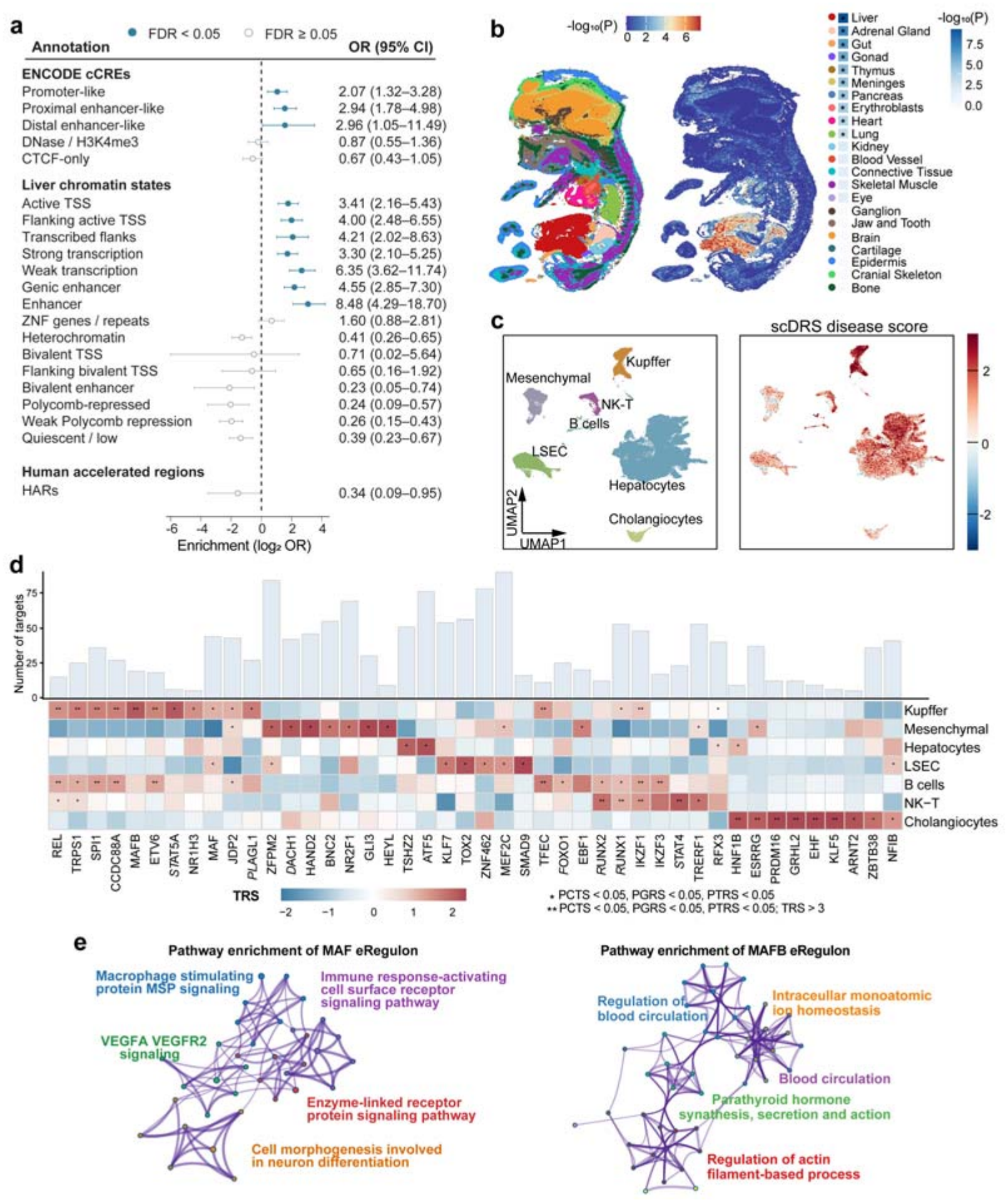
Cellular and regulatory contexts of MASH genetic susceptibility. **a**, Enrichment of 103 MASH-associated loci in genomic regulatory annotations. Points and horizontal bars show odds ratios (ORs) and 95% confidence intervals (CIs) on a log_2_ scale. Filled points indicate an FDR<0.05. cCREs, candidate cis-regulatory elements. TSS, transcription start site. HARs, human accelerated regions. **b**, Spatial mapping of MASH genetic associations using gsMap in a human embryonic section at Carnegie stage 23. The left panel shows tissue annotations, and the right panel shows spot-level associations colored by −log_10_(*P*). Colored squares beside tissue names indicate −log_10_ of the tissue-level Cauchy combination *P* value. Asterisks indicate significance after Bonferroni correction (*P* < 0.05/22). **c**, Uniform manifold approximation and projection (UMAP) of 68,398 human liver nuclei colored by cell type (left) and single-cell disease relevance score (scDRS, right). LSEC, liver sinusoidal endothelial cell. NK–T, natural killer and T cells. **d,** Cell-type-specific associations of 44 enhancer regulons (eRegulons) with MASH identified using scMORE. Bars indicate the number of target genes per eRegulon. Heatmap colors represent trait-relevant regulon scores (TRS) standardized across cell types for each eRegulon. A single asterisk indicates an empirical *P* < 0.05 for each of the cell-type specificity score (CTS), genetic relevance score (GRS) and TRS. Double asterisks additionally require a TRS > 3. **e,** Functional enrichment networks for the MAF and MAFB eRegulon gene sets. Nodes represent functional terms, and edges connect terms according to their similarity. Labels indicate representative terms from the five highest-ranked clusters for each gene set. MSP, macrophage-stimulating protein. VEGFA, vascular endothelial growth factor A. VEGFR2, vascular endothelial growth factor receptor 2.

We next examined the tissue distribution of MASH-associated genetic signals. LDSC analysis of specifically expressed genes (LDSC-SEG)^34^ showed nominal enrichment in hepatocyte and liver expression annotations (*P* = 2.46 × 10^-3^ and 2.50 × 10^-3^, respectively) **(Supplementary Table 14**). Consistently, spatial mapping using gsMap^35^ identified significant associations in 10 of 22 tissue categories in a human embryonic section at Carnegie stage 23, with the strongest signal in liver (*P* = 4.72 × 10^-10^), followed by adrenal gland (*P* = 3.86 × 10^-8^) and gut (*P* = 2.70 × 10^-7^) (**Fig. 3b**; **Supplementary Table 15**).

To resolve these associations at cellular resolution, we applied single-cell disease relevance scoring (scDRS)^36^ to 68,398 nuclei across seven human liver cell types. Kupffer cells showed the strongest association with MASH after Bonferroni correction (*P* = 1.32 × 10^-3^), whereas disease-relevance scores varied significantly among hepatocytes (*P* for heterogeneity = 6.99 × 10^-3^) (**Fig. 3c**; **Supplementary Tables 16-17**).

We next asked which cell-type specific enhancer-gene regulatory programs were associated with MASH. Using scMORE^37^, we integrated gene expression, chromatin accessibility and MASH genetic associations across 240 inferred enhancer regulons (eRegulons). Forty-four met the criteria for cell-type specificity, genetic relevance and trait relevance, yielding 67 eRegulon-cell type associations. Kupffer cells accounted for the largest number of associations (n = 15), whereas four eRegulons in hepatocytes were associated with MASH, corresponding to ATF5, HNF1B, RFX3 and TSHZ2 (**Fig. 3d**; **Supplementary Tables 18-19**). Among these regulatory programs, the MAF eRegulon was associated with MASH in both Kupffer cells and liver sinusoidal endothelial cells (LSECs; *P* = 2.00 × 10^-3^ and 9.99 × 10^-4^, respectively), consistent with the enrichment of MASH-associated loci in MAF-binding regions. Its target genes were enriched in pathways related to immune response-activating cell-surface receptors, macrophage-stimulating protein signaling and VEGFA-VEGFR2 signaling (**Fig. 3e**). The MAFB eRegulon was also associated with

MASH in Kupffer cells (trait-relevance *P* = 9.99 × 10^-4^) and comprised 19 target genes linked to 38 regulatory regions. Functional enrichment of its target genes implicated regulation of actin filament-based processes, blood circulation and intracellular monoatomic ion homeostasis (**Fig. 3e**).

### Genome-wide fine-mapping prioritizes high-confidence variants

To identify candidate causal variants underlying the MASH association signals, we fine-mapped 4,887,676 variants across 1,586 linkage disequilibrium (LD) blocks. We identified 253 local credible sets (LCSs) containing 5,508 unique variants, of which 19 had a posterior inclusion probability (PIP) > 0.9 (**Fig. 4a**). The median set size was 10 variants, and 19 sets contained a single variant **(Supplementary Tables 20-21**). Collectively, the credible sets accounted for an estimated 42.9% of SNP-based heritability. Of the 253 sets, 108 mapped to genome-wide significant loci, whereas the remaining 145 (57.3%) were outside these loci and accounted for an estimated 8.25% of SNP-based heritability.

**Fig. 4.**
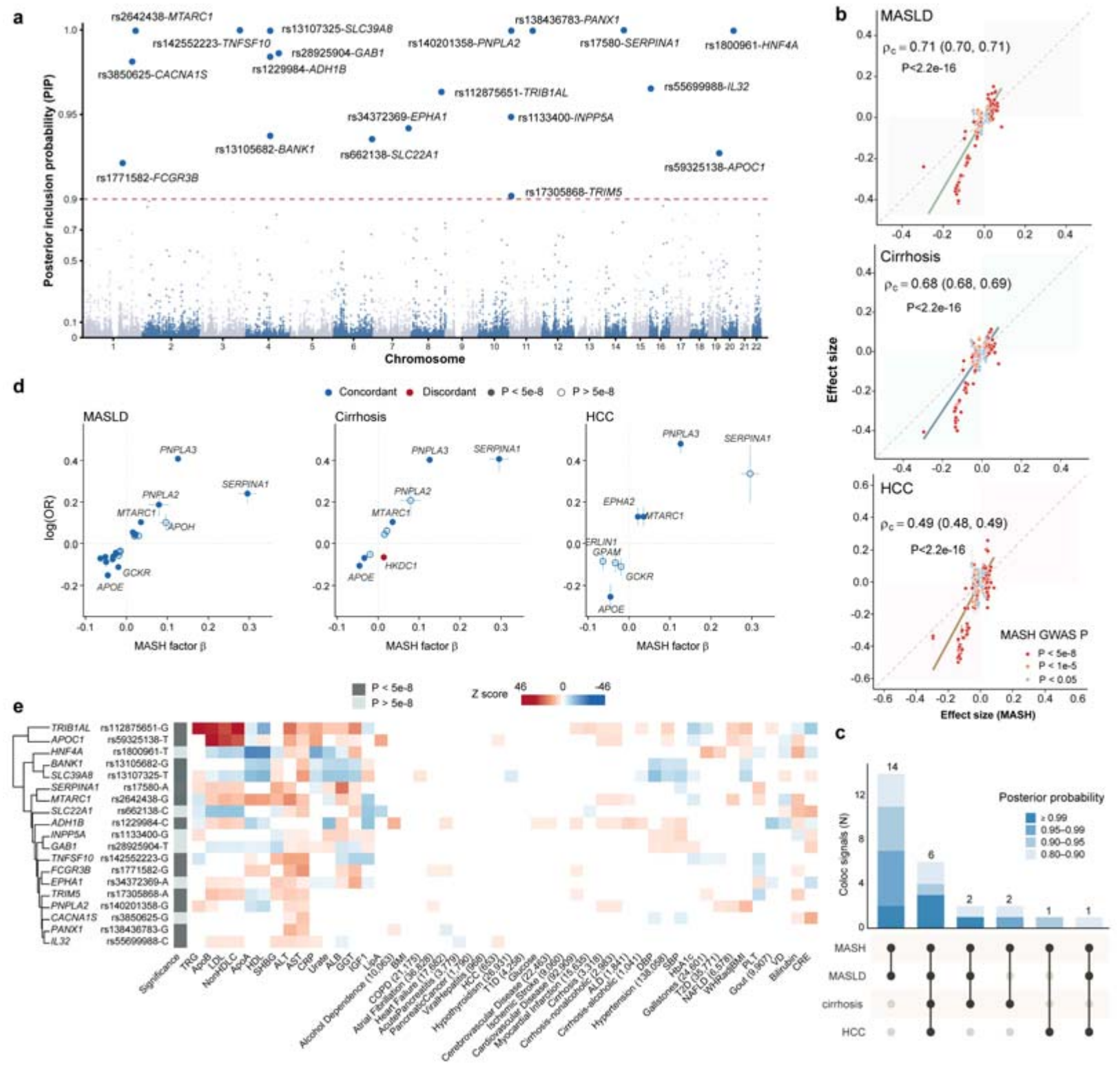
Genome-wide fine-mapping of MASH and phenotypic associations of prioritized variants. **a,** Genome-wide distribution of posterior inclusion probabilities (PIPs). Large blue circles highlight the 19 variants with PIP > 0.9, labeled by variant identifiers and nearby genes. The red dashed line marks PIP = 0.9. **b,** Concordance of allelic effects between MASH and each clinical liver disease (MASLD, cirrhosis and HCC) across credible-set variants. Error bars indicate ±1 standard error. Solid lines show linear fits with 95% confidence bands. Lin’s concordance correlation coefficient (ρc) is shown with its 95% confidence interval. **c,** Multi-trait colocalization of MASH and clinical liver diseases using HyPrColoc. Bars show the number of shared signals stratified by colocalization posterior probability (≥0.80). **d,** Comparison of allelic effects on MASH and clinical liver diseases at colocalized variants. Horizontal and vertical error bars indicate 95% CIs. Blue and red points denote concordant and discordant effects, respectively. Filled points indicate genome-wide significance (*P* < 5 × 10^-8^) in the corresponding clinical GWAS. **e,** Phenotypic associations of the 19 variants with PIP > 0.9 across 48 UKB phenotypes. Heatmap colors represent signed *Z* scores for associations meeting FDR < 0.05, aligned to the MASH-increasing allele. The gray annotation strip indicates genome-wide significance in the MASH GWAS. Numbers in parentheses indicate case counts for binary phenotypes.

Most credible-set variants were intronic (66.4%), and missense variants accounted for only 2.1% of all credible-set variants (**Supplementary Table 21**). Three variants formed single-variant credible sets with PIP = 1: the missense variants rs2642438 in *MTARC1* and rs13107325 in *SLC39A8*, and the intronic variant rs138436783 in *PANX1* (**Fig. 4a**). The *MTARC1* variant has previously been associated with liver fat and MASLD^12^, whereas *PANX1* has been implicated in hepatic glucose and lipid metabolism^30^. Consistent with their functional relevance, per-SNP heritability was enriched 32.0-fold in nonsynonymous variants and 11.1-fold in coding regions. Enrichment was also observed in evolutionarily ancient human promoter and enhancer annotations, at 12.9-fold and 10.2-fold, respectively (**Supplementary Table 22**; **Supplementary Fig. 7**).

### Shared genetic signals between MASH and other liver diseases

We next assessed the concordance of genetic effect estimates between MASH and other liver diseases across credible-set variants. Lin’s concordance correlation coefficients were 0.71 for MASLD, 0.68 for cirrhosis and 0.49 for HCC (all *P* < 2.2 × 10^-16^; **Fig. 4b**), indicating substantial agreement in genetic effect estimates, particularly for MASLD and cirrhosis. Multi-trait colocalization further identified 26 signals shared between MASH and at least one liver disease (posterior probability ≥ 0.8). Six signals mapping to *MTARC1*, *PNPLA3*, *SERPINA1*, *APOE*, *GPAM* and *GCKR* were shared across all four diseases and have previously been implicated in steatotic liver disease and cirrhosis^12,13,31,32^ (**Fig. 4c**; **Supplementary Table 23**).

The directions of genetic effects were concordant with those for MASH at all 23 MASLD and all eight HCC colocalization signals, and at nine of ten cirrhosis signals (**Fig. 4d**). At *PNPLA2*, rs140201358, previously associated with liver fat content^12,17^, colocalized across MASH, MASLD and cirrhosis with a posterior probability of 1.00. Its MASH-increasing G allele was also associated with a higher risk of cirrhosis (OR = 1.23, 95% CI = 1.14-1.33, *P* = 8.41 × 10^-8^) **(Fig. 4d**; **Supplementary Table 23**).

### Phenome-wide associations reveal heterogeneous cardiometabolic profiles of MASH-associated variants

To characterize the broader phenotypic associations of high-confidence variants (PIP > 0.9), we conducted phenome-wide association analyses of 19 variants across 48 phenotypes in UK Biobank (UKB). We identified 284 associations at FDR < 0.05, spanning all 19 variants and 43 phenotypes **(Fig. 4e**; **Supplementary Table 24)**. MASH-increasing alleles showed heterogeneous lipid and cardiovascular associations. For example, the T allele of rs59325138 at *APOE-APOC1* was associated with higher LDL cholesterol (β = 0.061), whereas the T allele of rs13107325 in *SLC39A8* was associated with higher AST (β = 0.053), lower LDL cholesterol (β = −0.024) and lower odds of hypertension (OR = 0.93, 95% CI = 0.92-0.95, FDR = 1.48 × 10^-11^). These contrasting associations highlight the heterogeneous cardiometabolic profiles of MASH-associated variants, consistent with previous genetic evidence distinguishing liver-predominant from systemic cardiometabolic components of MASLD^38^. Associations with clinical liver outcomes were also observed. For instance, at the *IL32* locus, the MASH-increasing C allele of rs55699988 (PIP = 0.966) was associated with higher ALT and AST levels and increased odds of HCC (OR = 1.19, 95% CI = 1.06-1.33, FDR = 0.010) **(Supplementary Table 24**).

### Prioritization of candidate effector genes

To prioritize candidate effector genes at MASH-associated loci, we integrated fine-mapped credible sets with gene-level functional evidence. FLAMES prioritized 133 distinct genes across 153 of the 253 local credible sets at an estimated cumulative precision threshold of 0.75 (**Fig. 5a**; **Supplementary Table 25**). These included established liver disease susceptibility genes, such as *PNPLA3*, *HSD17B13*, and *GCKR*. Other candidates included genes involved in insulin signaling (*INSR* and *IRS1*), biliary transport (*ABCB4* and *ABCB11*) and immune regulation (*FCGR2B*, *MERTK* and *MAFB*). Notably, *MAFB* was also implicated in the Kupffer-cell regulon analysis. *MERTK* encodes a macrophage receptor previously implicated in hepatic stellate-cell activation and fibrosis in experimental models of MASH^39^. Gene-set enrichment highlighted lipid and chemical homeostasis, alongside tube morphogenesis, circulatory system development and response to oxygen containing compound (**Fig. 5a**). FLAMES also prioritized candidates outside genome-wide significant loci, including *SLC33A1*, which encodes the endoplasmic reticulum acetyl-CoA transporter AT-1. Experimental studies have linked AT-1 activity to hepatic lipid metabolism and protein acetylation^40^. Additional candidates included *PANX1* and *GGH*, which were also highlighted by the preceding variant-level analyses (**Supplementary Table 25**).

**Fig. 5.**
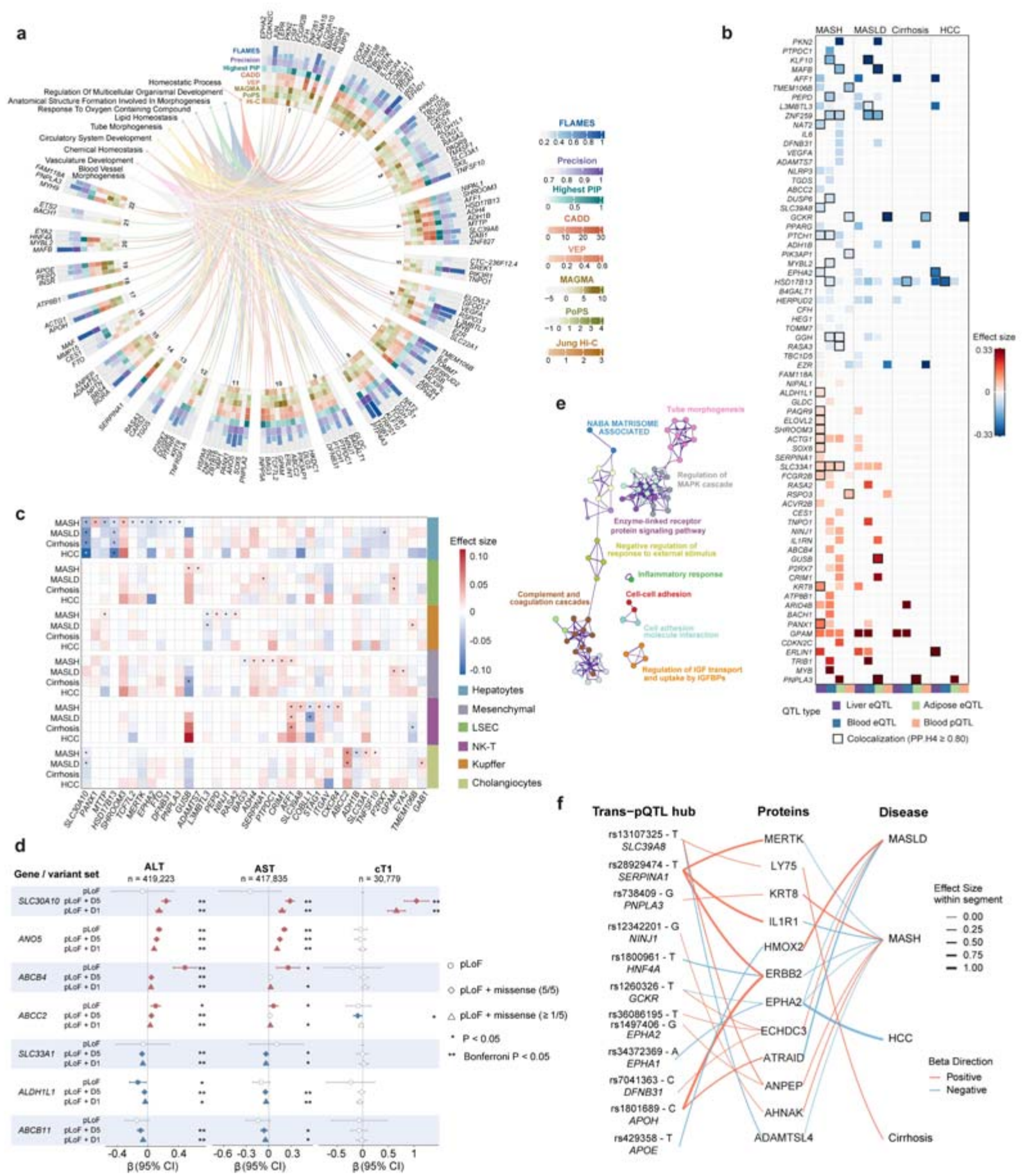
Prioritization of local effector genes and distal proteins associated with MASH. **a,** Circular plot of 133 candidate effector genes prioritized by FLAMES, grouped by chromosome. Concentric tracks represent FLAMES scores, estimated cumulative precision, the highest PIP of mapped variants and supporting evidence from CADD, VEP, MAGMA, PoPS and promoter capture Hi-C data. Chords connect prioritized genes to selected enriched biological processes. CADD, combined annotation-dependent depletion. VEP, Variant Effect Predictor. MAGMA, multi-marker analysis of genomic annotation. PoPS, polygenic priority score. **b,** Mendelian randomization (MR) associations of locally prioritized genes with the MASH, MASLD, cirrhosis and HCC using eQTLs from liver, whole blood and adipose tissue and plasma pQTLs. **c,** Cell-type-specific MR associations of 37 prioritized genes with the four liver disease outcomes across six liver cell populations. Asterisks indicate associations meeting FDR < 0.05. **d,** Rare coding variant burden associations with ALT, AST and cT1 for seven genes with at least one Bonferroni-significant association. Points and horizontal bars represent effect estimates and 95% CIs, respectively. **e,** Functional enrichment network of genes encoding circulating proteins linked to fine-mapped MASH variants through trans-pQTLs. **f,** Network linking fine-mapped MASH variants to circulating proteins and liver diseases. Trans-pQTL effects were aligned to the MASH-increasing allele of each variant. Edges connecting variants to proteins represent trans-pQTL associations, whereas edges connecting proteins to disease outcomes represent MR associations based on genetically proxied hepatic expression of the corresponding protein-coding genes.

### Molecular and cellular characterization of prioritized genes

To assess the relevance of FLAMES-prioritized genes to MASH and clinical liver diseases, we performed two-sample MR using bulk molecular QTL data from liver, adipose tissue and blood. We identified 245 associations involving 91 genes at FDR < 0.05, with strong colocalization support for at least one association in 38 genes **(Fig. 5b**; **Supplementary Tables 26-29)**. Among the established liver disease susceptibility genes, genetically proxied *PNPLA3* expression in adipose tissue was positively associated with all four outcomes, with strong colocalization support for MASLD and cirrhosis (PP.H4 = 0.931 and 0.992, respectively). Corresponding associations were not detected in liver, potentially reflecting differences in eQTL instrument availability and statistical power across tissues. In contrast, higher genetically proxied blood GCKR protein abundance was inversely associated with all four outcomes, with strong colocalization support (PP.H4 = 0.846-0.992).

Molecular QTL analyses provided further evidence linking genetically regulated gene expression to MASH susceptibility, highlighting several novel genes prioritized in the preceding analyses. For example, higher genetically proxied hepatic expression of *PANX1* was positively associated with MASH (β = 0.152, FDR = 2.12 × 10^-46^, PP.H4 = 0.986), as was *SLC33A1* expression across liver, adipose tissue and whole blood (PP.H4 = 0.926-0.957). Positive associations with MASH were also observed for hepatic *SHROOM3* and *ALDH1L1* expression, both supported by colocalization (**Fig. 5b**).

To delineate the cellular contexts of these associations, we performed MR using cell-type-specific eQTLs from human liver. We identified 57 associations involving 37 genes at FDR < 0.05, including eight genes not identified in bulk MR analyses (FDR < 0.05; **Fig. 5c**; **Supplementary Table 30**). Consistent with the bulk-tissue findings, genetically proxied expression of *PANX1* and *SHROOM3* in hepatocytes and *SLC33A1* in cholangiocytes was positively associated with MASH. Cell-type-specific analyses also revealed additional associations and differences in effect direction. Higher hepatocyte *SLC30A10* expression was inversely associated with all four outcomes, whereas *MTTP* expression showed opposing associations with MASH in hepatocytes and Kupffer cells.

We further examined whether these genetically implicated genes showed corresponding expression differences between MASH cases and controls (**Supplementary Fig. 8**; **Supplementary Tables 31-33)**. Consistent with the hepatocyte-specific MR findings, *SHROOM3* expression was higher in hepatocytes from individuals with MASH. Hepatocyte *SLC33A1* expression was also increased in MASH across both DESeq2 and edgeR analyses (log_2_ fold changes of 1.50 and 1.39, respectively, both Bonferroni-adjusted *P* < 0.05). In Kupffer cells, both methods identified lower expression of *MAF* and *MAFB* in MASH, linking disease-associated transcriptional changes to the enhancer regulatory programs implicated in our earlier analyses. Several prioritized genes showed widespread transcriptional alterations across liver cell types, most notably *TBC1D5*, which was upregulated in all ten cell types examined.

### Rare coding variation in prioritized genes

To obtain complementary genetic evidence for the prioritized genes, we examined whether rare coding variation in these genes was associated with quantitative traits capturing key aspects of liver pathology relevant to MASH. By aggregating predicted loss-of-function (pLoF) and damaging missense variants at the gene level, we assessed their associations across eight liver-related phenotypes. This analysis identified 24 associations across different variant masks involving seven genes and three phenotypes (ALT, AST and cT1) that passed Bonferroni correction (**Fig. 5d**; **Supplementary Tables 34-35**).

Several genes showed complementary patterns of association across expression-based MR and rare-variant analyses. At *SLC33A1*, for which higher genetically proxied expression was positively associated with MASH across multiple tissues, the combined burden of pLoF and damaging missense variants was associated with lower ALT under both missense thresholds (β = −0.075 and −0.064, unadjusted *P* = 2.00 × 10^-7^ and 2.40 × 10^-8^, respectively). A similar pattern was observed for *ALDH1L1*, for which higher genetically proxied liver expression was associated with MASH and rare coding variant burdens were associated with lower ALT and AST. Conversely, higher genetically proxied hepatocyte *SLC30A10* expression was inversely associated with all four liver disease outcomes, whereas both pLoF-plus-missense burdens were associated with higher ALT, AST and cT1 (**Fig. 5b-d**; **Supplementary Tables 30-34**). Together, the expression-based MR and rare-variant analyses provide complementary genetic evidence implicating *SLC33A1* and *SLC30A10* in hepatocellular injury.

### Trans-pQTL mapping extends genetic associations to distal proteins

Having prioritized local effector genes, we next investigated whether MASH-associated variants were also linked to distal circulating proteins. Using trans-pQTL data from the UK Biobank Pharma Proteomics Project (UKB-PPP), we mapped 127 fine-mapped variants from 68 credible sets to 671 distinct circulating proteins. The largest numbers of protein associations were observed for rs1260326 in *GCKR* (n = 286), rs28929474 in *SERPINA1* (n = 136) and rs13107325 in *SLC39A8* (n = 107) **(Supplementary Table 36)**. Functional enrichment of the corresponding protein-coding genes highlighted cell-cell adhesion, matrisome-associated pathways, inflammatory responses, and complement and coagulation cascades (**Fig. 5e**; **Supplementary Table 37**). These findings extended the functional landscape identified through local gene prioritization to extracellular matrix organization and immune-related processes, while also highlighting tube and blood vessel morphogenesis as shared themes across the two mapping approaches.

To assess the disease relevance of these proteins, we performed two-sample MR using liver eQTLs for their encoding genes. We identified 14 associations involving 12 genes at FDR < 0.05, including eight candidates not prioritized by FLAMES. Among these candidates, higher genetically proxied *AHNAK* expression was positively associated with MASH, with strong colocalization support (β = 0.069, PP.H4 = 0.997). Local and distal mapping converged on *EPHA2*, whose circulating protein abundance was associated with variants at the *GCKR* and *EPHA1* loci. Higher genetically proxied hepatic *EPHA2* expression was inversely associated with MASH (OR = 0.96, 95% CI = 0.95-0.97, PP.H4 = 0.997) and HCC (OR = 0.78, 95% CI = 0.72-0.85, PP.H4 = 0.984). Positive associations of hepatic *ANPEP* and *KRT8* expression with MASH also showed strong colocalization support (**Fig. 5f**; **Supplementary Table 38**).

### Clinical relevance of MASH genetic architecture

To assess the clinical relevance of the pathology-informed MASH genetic architecture, we constructed a polygenic risk score (PRS) and examined its associations with liver-related traits and clinical outcomes in UKB. Higher MASH PRS quartiles were associated with higher liver enzymes, bilirubin and liver fat and lower platelet counts (**Fig. 6a**; **Supplementary Table 39**). Higher polygenic susceptibility to MASH was also associated with an increased likelihood of advanced fibrosis as assessed using non-invasive fibrosis indices. From the lowest to the highest PRS quartile, the proportion of participants classified as high risk increased from 1.83% to 2.83% for the fibrosis-4 index (FIB-4), from 0.14% to 0.33% for the AST-to-platelet ratio index (APRI) and from 1.55% to 2.68% for the Forns index (all covariate-adjusted *P* for trend < 0.001) (**Fig. 6b**; **Supplementary Table 40**).

**Fig. 6.**
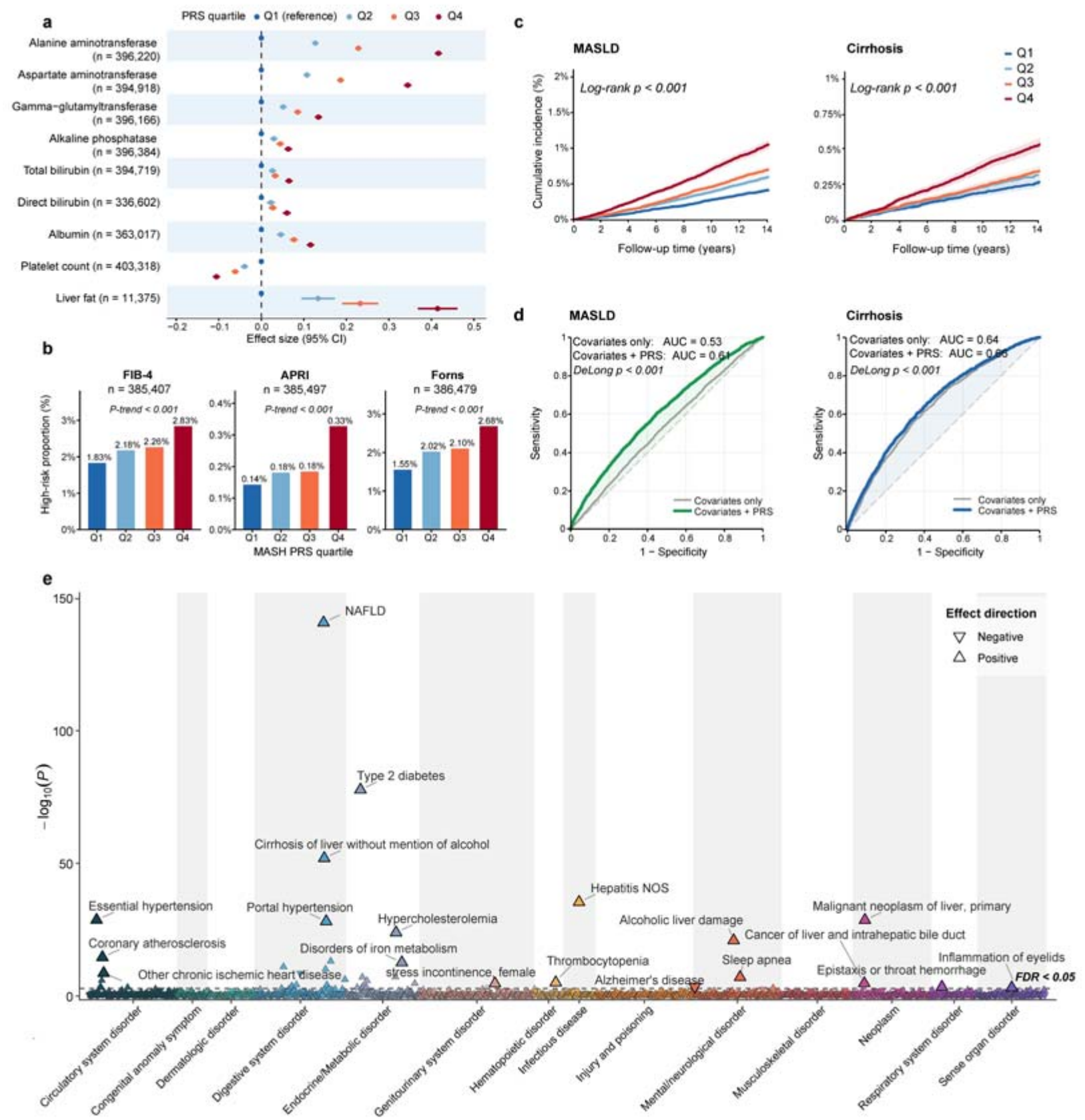
Polygenic risk stratification for liver disease and phenome-wide associations of the MASH polygenic risk score. **a,** Associations of the MASH polygenic risk score (PRS) with nine liver-related quantitative traits in UKB. Points and horizontal bars represent adjusted regression coefficients and 95% confidence intervals (CIs), respectively. Q1-Q4 indicate increasing quartiles of polygenic risk. **b,** Proportions of participants classified as being at high risk of advanced fibrosis across PRS quartiles according to FIB-4 >2.67, APRI >1.5 and Forns index (>6.9). *P* values are from adjusted trend tests across quartiles. **c,** Kaplan-Meier estimates of the cumulative incidence of MASLD and cirrhosis across PRS quartiles. Shaded bands indicate 95% CIs. *P* values were derived from overall log-rank tests. **d,** Receiver operating characteristic curves comparing the discrimination of incident MASLD and cirrhosis by models including age, sex and ten genetic principal components, with or without the MASH PRS. AUCs were compared using paired DeLong tests. **e,** Phenome-wide association analysis of the standardized MASH PRS across 1,480 phenotypes. The dashed line marks the cutoff corresponding to FDR <0.05.

Among 408,228 UKB participants free of diagnosed liver disease at baseline, a higher MASH PRS was associated with incident MASLD, cirrhosis and HCC (hazard ratios (HRs) per s.d. increase of 1.44, 1.32 and 1.22, respectively) (**Supplementary Table 41**). Compared with participants in the lowest PRS quartile, those in the highest quartile had higher risks of MASLD (HR = 2.53, 95% CI = 2.26-2.83) and cirrhosis (HR = 1.97, 95% CI = 1.70-2.29) (**Fig. 6c**; **Supplementary Table 42**). Adding the PRS to a baseline model comprising age, sex and ten genetic principal components improved discrimination for MASLD (AUC, 0.533 to 0.608, DeLong *P* = 5.75 × 10^-31^) and cirrhosis (AUC, 0.642 to 0.661, *P* = 1.69 × 10^-6^), with no significant improvement for HCC (AUC, 0.714 to 0.716, *P* = 0.622) (**Fig. 6d**; **Supplementary Table 43**).

To characterize the broader clinical correlates of MASH genetic susceptibility, we tested the PRS against 1,480 phenotypes and identified 43 associations at FDR < 0.05. The associations extended beyond liver disease to metabolic and cardiovascular conditions, including type 2 diabetes (OR per s.d. increase in PRS = 1.12, FDR = 1.33 × 10^-75^) and coronary atherosclerosis (OR = 1.05, FDR = 3.45 x 10^-13^) (**Fig. 6e**; Supplementary Table 44).

### Genetic evidence prioritizes approved drugs for MASH repurposing

To identify potential therapeutic opportunities for MASH, we performed biomarker-based drug-target MR across five pharmacological classes (**Supplementary Table 45**). Fourteen of 123 target–biomarker pairs involving nine targets were associated with lower MASH risk (global FDR <0.05). These targets mapped to 24 approved drugs, predominantly anti-inflammatory (11 of 117) and glucose-lowering agents (9 of 30) (**Fig. 7a**; **Supplementary Table 46**). The prioritized drugs included glucose-lowering agents with demonstrated histological benefits in steatohepatitis, such as pioglitazone, dapagliflozin, empagliflozin, and tirzepatide^41–44^. Genetically proxied HbA1c lowering at *PPARG*, *SLC5A2* and *GIPR* was associated with lower MASH risk (β = −0.569, −0.316 and −0.334, respectively), with distinct patterns of association across individual liver traits. Lower HbA1c at *PPARG* was associated with lower ALT, AST, cT1 and PDFF, compared with lower ALT and AST at *SLC5A2* and lower ALT, cT1 and PDFF at *GIPR*.

**Fig. 7.**
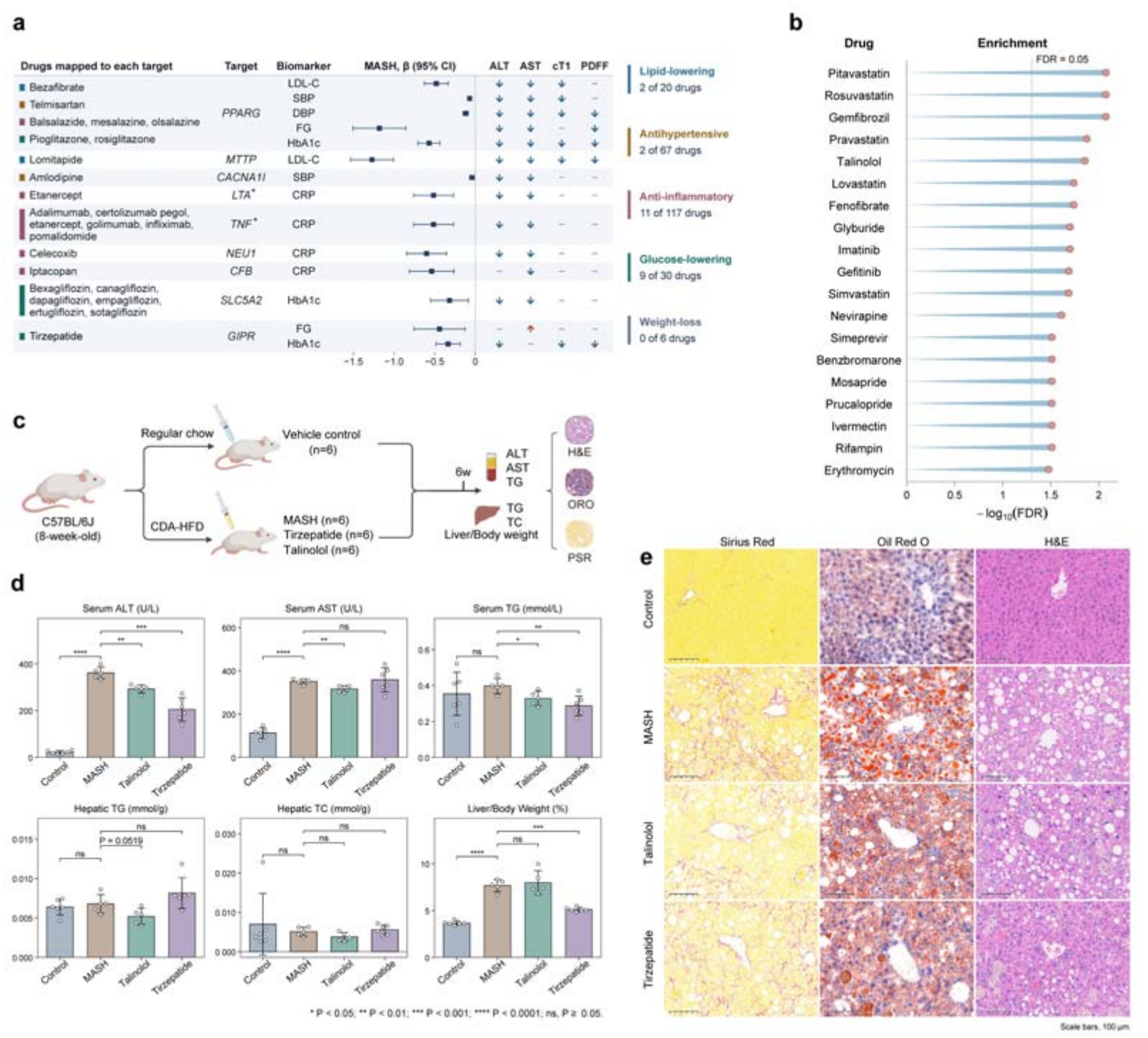
Genetics-guided drug repurposing and *in vivo* evaluation of talinolol in MASH. **a**, Biomarker-based drug-target MR estimates for 14 target-biomarker pairs associated with lower MASH risk (FDR < 0.05). Colored bars denote therapeutic classes. Counts indicate the number of drugs linked to these pairs out of all drugs screened in each class. Squares and horizontal lines represent effect estimates and 95% CIs, respectively. Downward and upward arrows indicate negative and positive associations with individual traits at FDR < 0.05, respectively. Asterisks denote shared genetic instruments for *LTA* and *TNF*. **b**, Drug-associated gene-set enrichment identified by conditional MAGMA analysis. Points indicate −log_10_(FDR). The dashed line marks FDR = 0.05. **c**, Experimental design of the diet-induced MASH mouse model. Eight-week-old male C57BL/6J mice received a control diet or a choline-deficient, L-amino acid-defined high-fat diet (CDA-HFD) for 8 weeks, followed by 6 weeks of treatment. Tirzepatide served as the positive control. **d**, Serum ALT, AST and triglycerides (TG), hepatic TG and total cholesterol (TC), and liver-to-body weight ratio. Data are presented as mean ± s.d. Each point represents one mouse (*n* = 6, 5, 5 and 6 for the control, vehicle-treated MASH, talinolol and tirzepatide groups, respectively). Comparisons with the vehicle-treated MASH group used two-sided Welch’s *t*-tests. **e**, Liver sections stained with Sirius Red for collagen deposition, Oil Red O (ORO) for neutral lipid accumulation and hematoxylin and eosin (H&E) for tissue morphology. Scale bars, 100 μm.

To extend drug discovery beyond the prespecified pharmacological targets, we tested 1,156 drug-associated gene sets for enrichment of MASH genetic associations using DRUGSETS. Nineteen drugs met the significance threshold (FDR <0.05), with four lipid-lowering agents previously investigated in steatotic liver disease ranking highest^45–48^. Talinolol, a selective β_1_-adrenoceptor antagonist, was the highest-ranked drug outside this class (fifth overall, *P* = 6.04 × 10^-5^, FDR = 0.014) (**Fig. 7b**; **Supplementary Table 47**). Its associated gene set comprised *ADRB1*, encoding its pharmacological target, and *ABCB1* and *ABCC2*, encoding efflux transporters involved in its disposition^49^.

Previous experimental studies have implicated β_1_-adrenergic signaling in hepatic lipid accumulation^50^, although the therapeutic potential of talinolol in MASH remains largely unexplored. We therefore selected talinolol for *in vivo* evaluation, with tirzepatide serving as a positive control given the *GIPR* association and its demonstrated efficacy in patients with MASH^44^.

### In vivo evaluation of talinolol in diet-induced MASH

We evaluated the effects of talinolol in a diet-induced mouse model of MASH following six weeks of treatment (**Fig. 7c**). Compared with vehicle-treated MASH mice, talinolol-treated mice had lower serum ALT (292.6 versus 361.6 U/L, *P* = 0.0015), AST (316.6 versus 351.0 U/L, *P* = 0.0044) and triglyceride concentrations (0.328 versus 0.398 mmol/L, *P* = 0.0277). Hepatic triglyceride concentrations were also lower, although the difference did not reach statistical significance (0.00520 versus 0.00679 mmol/g, *P* = 0.0519). No significant differences were observed in serum or hepatic total cholesterol or the liver-to-body weight ratio (**Fig. 7d**; **Supplementary Table 48**).

In the positive-control group, tirzepatide-treated mice had lower serum ALT (205.1 versus 361.6 U/L, *P* = 1.75 × 10^-4^), serum triglycerides (0.287 versus 0.398 mmol/L, *P* = 0.0042) and liver-to-body weight ratios (5.11% versus 7.66%, *P* = 4.45 × 10^-4^) than vehicle-treated MASH mice (**Fig. 7d**; **Supplementary Table 48**).

Histological examination provided additional evidence of hepatic changes following treatment (**Fig. 7e**). Compared with vehicle-treated MASH mice, talinolol-treated mice showed fewer large lipid droplets on Oil Red O staining and less extensive collagen staining on Sirius Red. Similar reductions in large lipid droplets were observed in the tirzepatide group. However, hepatocellular vacuolation remained evident on hematoxylin and eosin staining in talinolol-treated mice.

## Discussion

Although large-scale GWASs have substantially advanced our understanding of the genetic basis of hepatic steatosis, the genetic architecture of MASH remains less well characterized. Here, we leveraged the complementary information provided by five quantitative traits reflecting hepatic steatosis, hepatocellular injury and fibroinflammation to investigate genetic susceptibility to MASH. Our multivariate GWAS identified 103 loci associated with the MASH genetic factor. Integration of genetic associations with molecular and single-cell multiomic data implicated both established pathways of hepatic lipid metabolism and transcriptional programs involved in the regulation of Kupffer cells. These findings also guided the selection of talinolol for evaluation in a mouse model of MASH.

The limited availability of liver histology in large population cohorts has been a major obstacle to genetic studies of MASH. A previous GWAS using chronic ALT elevation as a proxy for MASLD demonstrated the utility of noninvasive phenotypes for genetic discovery, with several associations replicated in histologically characterized cohorts^30^. However, individual biomarkers capture only part of the pathological spectrum of MASH. MRI-PDFF provides a quantitative measure of hepatic steatosis, whereas cT1 correlates with hepatocellular ballooning, lobular inflammation and fibrosis even after accounting for steatosis^51^. Aminotransferases and platelet count provide complementary information on hepatocellular injury and fibrosis severity^52^. The hierarchical model provided a better fit to the genetic covariance structure than a single-factor model. One genetic dimension was characterized predominantly by aminotransferase levels and the other by hepatic fat content and cT1. Modeling the genetic covariance between these dimensions allowed us to investigate susceptibility to MASH while accommodating genetic variation specific to each dimension.

Several lines of evidence support the biological and clinical relevance of the MASH genetic factor. First, our analysis prioritized genes previously implicated in histologically defined steatohepatitis, including *PNPLA3* and *HSD17B13*, which have distinct effects on hepatic steatosis and inflammatory injury^22,31,53^. Second, the MASH factor showed substantial genetic correlations with MASLD, cirrhosis and HCC, with colocalization analyses identifying six genetic signals shared across all four phenotypes. Third, higher polygenic susceptibility to MASH was prospectively associated with an increased incidence of all three clinical outcomes. The addition of the MASH PRS to models incorporating age, sex and genetic principal components also improved discrimination for incident MASLD and cirrhosis.

Enrichment of MASH-associated loci in liver enhancers pointed to a role for transcriptional regulation. The regulatory effects of MASLD-associated noncoding variants can vary by cell type and stimulus^54^. Among seven liver cell populations, Kupffer cells showed the strongest association with MASH. We observed enrichment in MAF-binding regions and identified MASH-associated enhancer regulons for both MAF and MAFB in Kupffer cells. FLAMES also prioritized both genes, whose expression was lower in Kupffer cells from individuals with MASH. Liver-derived signals establish Kupffer cell identity through enhancer remodeling^55^, and experimental steatohepatitis disrupts this program^56^. Consistent with these observations, a recent spatial multiomics study of human liver documented progressive depletion of Kupffer cells accompanied by the emergence of phenotypically distinct macrophage populations during MASH progression^57^. These findings raise the question of whether MAF and MAFB help maintain Kupffer cell identity under metabolic stress.

Beyond the transcriptional regulation of resident macrophages, our findings at *PANX1* suggest a potential link between hepatocellular injury and monocyte recruitment. Pannexin 1 forms membrane channels that mediate ATP release from hepatocytes undergoing lipotoxic injury, thereby promoting monocyte migration^58^. A previous GWAS identified an association at this locus with chronic ALT elevation that did not replicate in a biopsy-defined MASLD cohort^30^. Our fine-mapping analysis prioritized a single intronic variant in *PANX1*, and higher genetically proxied *PANX1* expression in both liver tissue and hepatocytes was associated with greater MASH susceptibility. In experimental steatohepatitis, genetic deletion of *Panx1* attenuated lobular inflammation and hepatocellular injury without significantly altering steatosis^59,60^. Conversely, hepatic overexpression of *Panx1* ameliorated steatosis in mice fed a high-fat diet, potentially through suppression of lipogenesis and activation of AMPK-dependent autophagy^60,61^. These findings raise the possibility that pannexin 1 has context-dependent roles in hepatic lipid metabolism and inflammatory responses to lipotoxic injury.

Genome-wide fine-mapping extended gene discovery beyond the 103 genome-wide significant loci, identifying additional candidates supported by multiple lines of genetic evidence. One such candidate was *SLC33A1*, which encodes AT-1, an endoplasmic reticulum acetyl-CoA transporter. Higher genetically proxied *SLC33A1* expression was associated with greater MASH susceptibility across multiple tissues, and hepatocyte expression was elevated in individuals with MASH. Complementary evidence came from rare coding variants, with the combined burden of pLoF and damaging missense variants associated with lower ALT. These findings raise the possibility that reducing *SLC33A1* expression could attenuate hepatocellular injury. Experimental studies have linked impaired AT-1 activity to hepatic steatosis in mice^40^, whereas a recent structural and functional study established a role for *SLC33A1* in glutathione transport and endoplasmic reticulum redox homeostasis^62^. Whether these distinct metabolic functions differentially influence hepatic lipid accumulation and hepatocellular injury warrants investigation.

Our findings also implicated *SLC30A10*, which encodes a manganese efflux transporter. Inherited *SLC30A10* deficiency leads to hepatic manganese accumulation and can cause cirrhosis^63^. Previous population-based studies have associated the *SLC30A10* p.Thr95Ile variant with elevated aminotransferase levels and higher cT1^64^, and rare coding variation in *SLC30A10* has been associated with increased liver disease risk^65^. Consistent with these findings, the combined burden of pLoF and damaging missense variants in *SLC30A10* was associated with higher ALT, AST and cT1 in our study. Our cell-type-specific MR analyses further suggested that higher genetically proxied *SLC30A10* expression in hepatocytes was inversely associated with all four liver phenotypes. Notably, p.Thr95Ile retains manganese transport activity in experimental models^66^. The expression analyses suggest that lowering *SLC33A1* expression or increasing hepatocyte *SLC30A10* expression could represent potential strategies for attenuating hepatocellular injury. However, the functional consequences of the associated coding variants remain incompletely understood. Establishing how these variants alter transporter function will be important for assessing the therapeutic potential of both genes.

Genetic variants can influence disease susceptibility through molecular pathways extending beyond their local genomic context. By integrating trans-pQTL mapping with liver eQTL-based MR, we identified eight additional candidate genes that were not prioritized by FLAMES. One example was *AHNAK*, which encodes a large scaffold protein involved in metabolic regulation. The MASH-associated variant rs12342201 at the *NINJ1* locus was associated in trans with circulating AHNAK levels, and higher genetically proxied hepatic AHNAK expression was associated with greater MASH susceptibility, with strong colocalization support. Consistent with our findings, *Ahnak* deficiency attenuates diet-induced hepatic steatosis in mice, partly through induction of FGF21 and enhanced fatty acid oxidation^67^. These findings highlight the value of integrating genetic associations with the circulating proteome to uncover candidate disease genes beyond those implicated by local mapping.

Our findings also illustrate the potential of human genetics to inform drug repurposing for MASH. Biomarker-based drug-target MR implicated *PPARG*, *SLC5A2* and *GIPR*, consistent with histological improvements observed in randomized trials of pioglitazone, dapagliflozin and tirzepatide, respectively^41,42,44^. Drug-gene set enrichment further nominated talinolol, a selective β_1_-adrenoceptor antagonist with largely unexplored therapeutic potential in MASH. Previous experimental studies have implicated sympathetic signaling in hepatic lipid metabolism, with selective hepatic sympathetic denervation attenuating steatosis in obese mice^68^ and β_1_-adrenoceptor blockade reducing lipid accumulation in isolated hepatocytes^50^. In our mouse model of MASH, talinolol treatment reduced serum aminotransferase and triglyceride concentrations. These findings warrant further investigation of β_1_-adrenergic signaling in MASH, particularly its contribution to hepatocellular injury and hepatic lipid metabolism.

Several limitations warrant consideration. First, our genetic model relied on noninvasive measures of MASH pathology and did not directly capture hepatocellular ballooning or lobular inflammation. Although the genetic factor showed substantial overlap with clinically manifest liver disease, the extent to which the identified associations distinguish MASH from isolated steatosis remains to be established. Studies in histologically characterized cohorts with comparable levels of hepatic steatosis could help resolve this question, and longitudinal studies with paired liver biopsies could further delineate genetic contributions to fibrosis progression. Second, the predominantly European ancestry of the discovery populations limits the generalizability of our findings. Finally, the small treatment groups and qualitative histological assessment in our mouse study preclude firm conclusions regarding the effects of talinolol on steatohepatitis and fibrosis.

By integrating complementary features of MASH pathology, our study extends the genetic characterization of steatotic liver disease beyond hepatic fat accumulation to processes involved in hepatocellular injury and immune regulation. These findings provide a foundation for dissecting the molecular mechanisms underlying MASH susceptibility and guiding genetically informed therapeutic development.

## Methods

### Ethics

UKB received ethical approval from the North West Multi-centre Research Ethics Committee (REC reference 11/NW/0382). All participants provided informed consent. All animal experiments were approved by the Institutional Animal Care and Use Committee (IACUC) of Fudan University (approval no. SLA20260346-01) and conducted in accordance with institutional guidelines.

### GWAS summary statistics for MASH-related traits

We assembled GWAS summary statistics for five quantitative traits reflecting hepatic steatosis, hepatocellular injury and fibroinflammation **(Supplementary Table 1)**. We conducted a GWAS of cT1 in 28,665 UKB participants of European ancestry (**Supplementary Figs. 1-2)** and obtained published GWAS summary statistics for PDFF from 32,858 White British UKB participants^69^. European-ancestry GWAS summary statistics for ALT, AST and PLT were obtained from the Million Veteran Program (MVP)^70^, with maximum sample sizes of 406,803, 389,192 and 407,021, respectively.

Following quality control and harmonization, we estimated SNP-based heritability for each trait using univariate LDSC (v1.0.1)^71^ with HapMap3 SNPs and European-ancestry LD scores (**Supplementary Tables 2-3**). The rationale for trait selection, cohort characteristics, cT1 GWAS procedures and quality-control criteria are described in the **Supplementary Information**.

### Exploratory and confirmatory factor analysis

We estimated the genetic covariance matrix and its corresponding sampling covariance matrix using multivariable LDSC implemented in Genomic SEM^25^. PLT effect estimates were reverse-coded to align lower platelet counts with greater susceptibility to advanced liver fibrosis. We performed EFA using genetic covariance estimates from odd-numbered autosomes to examine one- and two-factor solutions. We subsequently performed confirmatory factor analysis (CFA) using even-numbered autosomes to compare a common-factor model with a hierarchical model. In the hierarchical model, ALT, AST and reverse-coded PLT loaded on one first-order factor, whereas PDFF and cT1 loaded on a second. Both first-order factors loaded on a higher-order MASH factor. Models were fitted using diagonally weighted least squares (DWLS). Overall model fit was evaluated using the *χ*^2^ statistic, CFI, Akaike information criterion (AIC) and SRMR. Details of factorability assessment, parallel analysis and model identification are provided in the **Supplementary Information** (**Supplementary Tables 4-7**).

### Multivariate GWAS of the MASH factor

We fitted the hierarchical model to genetic covariance estimates from all autosomes and tested individual SNPs for association with the higher-order MASH factor using Genomic SEM^25^. The sampling covariance matrix accounted for dependencies among the contributing GWAS estimates, including those arising from sample overlap. SNP effects were estimated using DWLS with measurement loadings held fixed across SNPs. Standard errors of the contributing GWAS effect estimates were adjusted using their respective univariate LDSC intercepts. The final analysis included 4,901,762

SNPs. Genome-wide significance was defined as *P* < 5 × 10^-8^. SNP-level model specification and effective sample size estimation are described in the **Supplementary Information**.

### Identification and annotation of genomic loci

We defined genomic loci using FUMA SNP2GENE (v1.5.2)^26^ and European-ancestry LD data from the 1000 Genomes Project Phase 3. We subsequently performed conditional and joint association analysis (COJO) using GCTA (v1.94.0 beta)^27^ to identify conditionally independent signals among FUMA lead variants, with UKB genotypes serving as the LD reference. Variants were annotated using ANNOVAR^72^ and cross-referenced against the NHGRI–EBI GWAS Catalog^73^. COJO-selected variants were additionally evaluated for regulatory evidence using RegulomeDB^29^ **(Supplementary Tables 8-9)**.

To assess locus novelty, we compared MASH-associated loci with genome-wide significant variants for MASLD and MASH identified in the GWAS Catalog. A locus was classified as previously unreported if no significant association mapped within its genomic boundaries or the 250-kb flanking regions on either side^74^. Detailed locus definitions and annotation procedures are provided in the **Supplementary Information**.

### Genetic overlap with contributing traits and clinical liver diseases

We performed fixed-effect inverse-variance-weighted meta-analyses of European-ancestry GWAS summary statistics for MASLD, cirrhosis and HCC across five cohorts using METAL^75^ (**Supplementary Table 10)**. We estimated genetic correlations between the MASH factor and each of the five contributing traits and three clinical liver disease outcomes using bivariate LDSC **(Supplementary Table 11)**. To assess regional overlap, we identified lead variants for each comparison phenotype located within 250 kb of a MASH lead variant on the same chromosome. Variants falling within multiple MASH windows were assigned to the nearest MASH lead variant. Regional overlap across phenotypes was visualized using Fuji plots (v1.0.3) (**Supplementary Table 12)**.

### Genomic regulatory element enrichment

We assessed the enrichment of 103 MASH-associated loci across genomic regulatory annotations using LOLA^76^. Annotations included ENCODE candidate cis-regulatory elements (Registry V3)^77^, 15-state ChromHMM annotations from 127 Roadmap and ENCODE reference epigenomes^78^, binding sites for 492 transcription factors^79^ and human accelerated regions^80^. We defined overlap as an intersection of at least 1 bp and used one-sided Fisher exact tests. We considered an FDR<0.05 statistically significant **(Supplementary Table 13)**.

### Tissue-specific heritability enrichment

We applied LDSC-SEG^34^ in LDSC (v1.0.1) to test 205 tissue and cell-type expression annotations from GTEx (53 annotations) and Franke (152 annotations). Each annotation was tested conditional on the baseline-LD model^81^ using European-ancestry LD scores and HapMap3 regression weights. Positive annotation coefficients with one-sided *P* <0.05 were considered nominal evidence of enrichment (**Supplementary Table 14)**.

### Spatial mapping of genetic associations

We integrated MASH GWAS summary statistics with spatial transcriptomic data using gsMap^35^. We analyzed a Stereo-seq section of a human embryo at Carnegie stage 23 (CS23_E2S10, bin50) from the Human Early Embryogenesis Spatiotemporal Transcriptomic Atlas^82^. gsMap estimated spot-specific gene expression specificity by incorporating information from neighboring spots and mapped these scores to SNP annotations for stratified LDSC. We combined spot-level *P* values within each of the 22 annotated tissue categories using the Cauchy combination test and applied a Bonferroni-corrected significance threshold of *P* <0.05/22 **(Supplementary Table 15).**

### Single-cell disease relevance scoring

We applied scDRS^36^ to single-nucleus RNA-sequencing profiles from 68,398 human liver nuclei across seven cell populations (GSE296875)^83^. We derived the MASH-associated gene set from gene-level association statistics generated using MAGMA^84^ and calculated disease relevance scores relative to 1,000 matched control gene sets. We assessed cell-type-level associations with MASH and heterogeneity in disease relevance scores within each cell type. We applied Bonferroni correction across the seven cell-type association tests (**Supplementary Information and Supplementary Tables 16-17**).

### Cell-type-specific regulatory network analysis

We used scMORE^37^ to integrate paired single-nucleus RNA expression and chromatin accessibility profiles^83^ with MASH variant- and gene-level associations. We prioritized eRegulons on the basis of their cell-type specificity, genetic relevance and trait-associated regulon scores. We further characterized the biological processes and pathways associated with the MAF and MAFB eRegulons using Metascape^85^. Details of network inference, regulon scoring and functional enrichment analysis are provided in the **Supplementary Information and Supplementary Tables 18-19.**

### Genome-wide fine-mapping and functional annotation

We performed genome-wide fine-mapping using SBayesRC implemented in GCTB (v2.5.5)^86^. This approach jointly models SNP effects across the genome by integrating GWAS summary statistics, LD information and functional annotations. We constructed LCSs with a cumulative PIP ≥ 0.90 and estimated the proportion of SNP-based heritability attributable to each set. We annotated credible-set variants using the Ensembl Variant Effect Predictor (VEP)^87^ and estimated per-SNP heritability enrichment across functional annotations (**Supplementary Information and Supplementary Tables 20–22**).

### Cross-trait effect-size concordance and colocalization

We assessed the concordance of allele-aligned effect estimates for fine-mapped variants between the MASH factor and each of the three clinical liver disease outcomes using Lin’s concordance correlation coefficient^88^. We performed multitrait colocalization using HyPrColoc^89^ to identify genetic signals shared across MASH, MASLD, cirrhosis and HCC. For each LCS, we extended the interval by 250 kb on either side and harmonized effect alleles across the four GWAS datasets. Regions containing at least five shared variants were included. We used branch-and-bound clustering with regional selection and specified regional and alignment thresholds of 0.50 and 0.80, respectively. We retained trait clusters that included MASH and had a colocalization posterior probability ≥ 0.80 and a regional probability ≥ 0.50 (**Supplementary Table 23**).

### Phenotypic associations of fine-mapped variants

We examined associations of 19 variants with PIP > 0.90 across 48 UKB phenotypes, comprising 23 binary and 25 quantitative traits. Binary phenotypes were defined using International Classification of Diseases, tenth revision (ICD-10), codes. Quantitative phenotypes underwent rank-based inverse normal transformation after median imputation of missing measurements. We tested associations under an additive genetic model using linear or logistic regression in PLINK 2^90^, with Firth fallback for binary phenotypes and a minimum minor allele count of 20. Models were adjusted for age, sex, body mass index (BMI), smoking status, household income, alcohol intake frequency, moderate physical activity, educational attainment and the first ten genetic principal components (PCs). We aligned effect estimates to the MASH-increasing allele and associations with FDR < 0.05 were considered statistically significant (**Supplementary Table 24**).

### Effector gene prioritization

We used FLAMES^91^ to prioritize candidate effector genes at fine-mapped loci by integrating variant PIPs, functional variant-to-gene annotations and polygenic priority scores (PoPS)^92^. For each LCS, we retained the highest-ranked gene if its estimated cumulative precision exceeded 0.75. After removing duplicate genes across loci, we obtained 133 candidate effector genes for downstream analyses **(Supplementary Information and Supplementary Table 25).**

### Molecular QTL Mendelian randomization and colocalization

We performed two-sample MR to evaluate associations of genetically proxied gene expression and circulating protein abundance with the MASH factor, MASLD, cirrhosis and HCC. For the 133 FLAMES-prioritized genes, we obtained eQTL data from liver^93^, subcutaneous adipose^94^ and whole-blood^95^, together with plasma pQTL data from published proteomic studies^96–102^. We also performed cell-stratified MR using cis-eQTL data from six liver cell types profiled in 39 donors^83^.

We estimated associations using the Wald ratio or inverse-variance weighting and defined significance at FDR < 0.05. Colocalization was assessed using coloc^103^, with PP.H4 ≥ 0.80 indicating strong support for a shared association signal. Instrument selection, sensitivity analyses and multiple-testing procedures are described in the **Supplementary Information and Supplementary Tables 26-30**.

### Cell-type-specific differential expression

We examined the expression of FLAMES-prioritized genes in human liver single-nucleus RNA-sequencing data from 21 individuals with MASH (GSE202379)^104^ and four healthy liver donors^105^. We aggregated raw expression counts by donor within each cell type and performed differential expression analysis using DESeq2 Wald tests^106^ and edgeR quasi-likelihood *F*-tests^107^. We retained prioritized genes with an absolute log_2_ fold change ≥ 1 and Bonferroni correction was applied (**Supplementary Information and Supplementary Tables 31-33**).

### Rare coding variant association analyses

We examined rare coding variation in the 133 FLAMES-prioritized genes using whole-exome sequencing (WES) data from 439,382 UKB participants who passed quality control. We constructed three nested variant masks comprising pLoF variants alone or in combination with missense variants predicted to be deleterious under different criteria. We restricted these analyses to variants with an alternate allele frequency <1%. We performed gene-based burden and single-variant association tests across eight liver-related phenotypes using REGENIE (v4.1.3)^108^. We applied Bonferroni corrections to the burden and single-variant analyses (**Supplementary Information and Supplementary Tables 34-35**).

### Trans-pQTL mapping

To identify distal molecular associations, we matched fine-mapped MASH variants to published trans-pQTLs derived from the UKB-PPP^109^. We defined a trans-pQTL as a variant located more than 1 Mb from the transcription start site of the gene encoding the associated protein or on a different chromosome. We mapped circulating proteins to their encoding genes and assessed functional enrichment using Metascape. We subsequently performed two-sample MR to evaluate associations of genetically proxied hepatic expression of the trans-pQTL-mapped genes with the MASH factor and the three clinical liver disease outcomes. We selected liver eQTLs at *P* <1 × 10^-5^ and F >10 and performed LD clumping at *r*^2^ < 0.01. We evaluated MR associations at FDR < 0.05 and assessed colocalization of significant associations using the procedures described above **(Supplementary Tables 36-38)**.

### UK Biobank study population and polygenic risk score construction

We constructed a genome-wide PRS for MASH using PRS-CS-auto^110^ and applied it to independent UKB participants^111^. We restricted the analysis to participants who self-identified as White and excluded those with recorded loss to follow-up, discordance between reported and genetically inferred sex, unavailable genotype data or UKB flags for excess heterozygosity, genotype missingness or relatedness. To reduce overlap with the contributing imaging GWASs, we excluded participants with measurements in fields 40061 (PDFF) or 40062 (cT1) at the first imaging assessment, remaining 418,722 participants. We standardized the PRS to a mean of zero and a standard deviation of one and categorized participants into quartiles of increasing polygenic susceptibility. Details of PRS construction are provided in the **Supplementary Information**.

### Associations with liver biomarkers and fibrosis risk

We assessed associations of the MASH PRS with ALT, AST, gamma-glutamyl transferase (GGT), alkaline phosphatase (ALP), total and direct bilirubin, albumin, PLT and liver PDFF using multivariable linear regression. We modeled the PRS continuously and by quartile, with the lowest quartile as the reference. Models were adjusted for age, sex, BMI, smoking status, alcohol intake frequency, ten genetic PCs, genotyping array and assessment center. We used baseline covariates for blood biomarkers and imaging-visit covariates for PDFF (UKB field 24352). We calculated heteroskedasticity-robust 95% CIs using the HC3 estimator and expressed association estimates in phenotype standard deviation units (**Supplementary Table 39**).

We evaluated fibrosis risk using three noninvasive indices calculated from baseline measurements, comprising the AST-to-platelet ratio index (APRI), fibrosis-4 index (FIB-4) and Forns index^112^. We classified participants into low-, intermediate- and high-risk categories using established cutoffs. For each index, we used logistic regression to estimate the odds of high versus low or intermediate fibrosis risk across PRS quartiles, adjusting for the same baseline covariates. We assessed linear trends by modeling quartile rank as a continuous variable. BH-FDR correction was applied **(Supplementary Table 40).**

### Association with incident liver disease

We included 408,228 UKB participants without recorded liver or biliary disease before recruitment. We defined outcomes from hospital inpatient ICD-10 codes and diagnosis dates. We defined cirrhosis-related disease using ICD-10 codes K70.2–K70.4, K74.0–K74.2, K74.6, K76.6, I85.0 and I85.9. We further classified these outcomes as alcohol-related (K70.2–K70.4) or non-alcohol-related (all remaining codes). Additional outcomes included alcohol-related fatty liver disease (K70.0), MASLD (K76.0) and HCC (C22.0 or C22.9)^32^. Follow-up began at recruitment and ended at the first qualifying diagnosis or, for participants without an event, the last observed case date for the corresponding outcome.

We used Cox proportional hazards models to estimate HRs and 95% CIs per standard deviation increase in the MASH PRS. Models were adjusted for age, sex, BMI, smoking status, household income, alcohol intake frequency, physical activity, educational attainment and ten genetic PCs. For MASLD, cirrhosis and HCC, we estimated associations across PRS quartiles using the lowest quartile as the reference. We calculated incidence rates per 100 person-years and compared Kaplan-Meier curves across quartiles using overall log-rank tests (**Supplementary Tables 41-42**).

### Incremental model performance

We assessed the incremental predictive performance of the MASH PRS for incident MASLD, cirrhosis and HCC. For each outcome, we compared a baseline logistic regression model including age, sex and ten genetic PCs with an extended model that additionally included the standardized PRS.

We quantified changes in observed-scale Nagelkerke’s *R*^2^ and the area under the receiver operating characteristic curve (AUC). We calculated AUCs using the R package pROC and compared them using paired DeLong tests. We obtained percentile-based 95% CIs for differences in AUC from 1,000 bootstrap replicates stratified by case-control status (**Supplementary Table 43**).

### Phenome-wide association analysis

We performed a phenome-wide association study (PheWAS) to characterize the broader phenotypic associations of polygenic susceptibility to MASH. We derived phenotypes from hospital inpatient records, death registries and primary care data and harmonized them using phecodes. After excluding phenotypes with fewer than 20 cases, we retained 1,480 phenotypes for analysis. We tested associations with the standardized MASH PRS using logistic regression adjusted for age, sex, BMI and ten genetic PCs. Multiple testing was controlled with FDR < 0.05 defining statistical significance **(Supplementary Table 44).**

### Genetics-guided drug repurposing

#### Biomarker-based drug-target MR

We performed two-sample MR to assess whether genetically proxied modulation of established pharmacological targets was associated with the MASH factor. We curated direct drug–target relationships with a defined mode of action from DrugBank^113^ for approved lipid-lowering, antihypertensive, anti-inflammatory, glucose-lowering and weight-loss medications (**Supplementary Table 45**). We used *cis*-variants associated with seven downstream biomarkers to proxy target modulation and oriented MR estimates toward lower levels of the corresponding biomarker. We prioritized target-biomarker pairs associated with lower MASH risk at FDR < 0.05 and reported their associations with ALT, AST, cT1 and PDFF (**Supplementary Information and Supplementary Table 46)**.

#### Drug-associated gene-set enrichment

We used DRUGSETS^114^ to test whether genes encoding the targets or known interactors of individual drugs showed stronger genetic associations with MASH than other drug-related genes. We performed one-sided competitive gene-set tests using MAGMA (v1.10), conditioning on membership in the background set of 2,108 drug-related genes. We applied Benjamini-Hochberg correction across 1,156 drug-associated gene sets and defined statistical significance at FDR < 0.05 **(Supplementary Information and Supplementary Table 47)**.

### In vivo evaluation of talinolol

#### Diet-induced MASH model

We fed 8-week-old male C57BL/6J mice a choline-deficient, L-amino acid-defined high-fat diet (CDA-HFD) for 8 weeks to induce MASH. Age-matched controls received a control diet. Mice with diet-induced MASH subsequently received vehicle, talinolol or tirzepatide for 6 weeks. Tirzepatide served as the positive control.

#### Biochemical and histological assessments

We measured circulating ALT and AST activities, quantified triglyceride and total cholesterol concentrations in blood and liver, and calculated the liver-to-body weight ratio. The biochemical analysis included six vehicle-treated controls and mice with MASH treated with vehicle, talinolol or tirzepatide. We compared each treatment group with the vehicle-treated MASH group using two-sided Welch’s *t*-test. We assessed liver morphology, neutral lipid accumulation and collagen deposition using hematoxylin and eosin, Oil Red O and Sirius Red staining, respectively. Experimental procedures and histological assessments are detailed in the **Supplementary Information.**

## Data availability

All epidemiological data are available in the UK Biobank, and are subject to registration and application processes (https://www.ukbiobank.ac.uk/) under application number 92718. Human embryonic spatial transcriptomic data were obtained from the Human Early Embryogenesis Spatiotemporal Transcriptomic Atlas (HESTA; https://db.cngb.org/hesta/download/). Human liver single-nucleus sequencing data were obtained from the Gene Expression Omnibus (GEO) under accession numbers GSE296875 and GSE202379 (https://doi.org/10.5281/zenodo.17735506). Liver cell-type-specific eQTL summary statistics are available from Zenodo (https://doi.org/10.5281/zenodo.18944877). Other publicly available GWAS and molecular QTL summary statistics used in this study can be accessed through the original publications and data repositories cited in the paper. GWAS summary statistics for liver cT1 and the MASH genetic factor generated in this study will be made publicly available upon publication.

## Code availability

No custom code was produced.

## Author contributions

X.C., Z.L. and D.S. jointly supervised the research. Z.L. and M.D. conceived and designed the experiments. M.D., S.Z., and K.S. performed the statistical analysis. F.W., H.G., L.Y., D.S., and T.P. performed bench works. M.D., Z.L., F.W., and D.S. wrote the manuscript. All authors provided critical revisions of the draft and approved the submitted draft. The corresponding authors attest that all listed authors meet authorship criteria and that no others meeting the criteria have been omitted.

